# Examining the ‘last mile’ of non-institutional deliveries in India: An analysis of state-level trends across three rounds of the National Family Health Survey (NFHS-4 to NFHS-6)

**DOI:** 10.64898/2026.12.14.26370402

**Authors:** Rakhi Ghoshal, Priti Patil, Jasleen Kaur, Nobhojit Roy

## Abstract

India has made substantial progress in expanding institutional delivery coverage through financial incentives, improvements in healthcare infrastructure and community-based interventions. However, the persistence of non-institutional deliveries, despite several national maternal health programmes, raises questions about residual inequities in access to maternity care. This study examines the magnitude and direction of changes in the prevalence of non-institutional deliveries across Indian states and union territories over the past decade, identifying geographical variations in progress and areas requiring policy and programmatic prioritisation.

This ecological study analysed data from three rounds of the National Family Health Survey (NFHS-4, 2015-16; NFHS-5, 2019-21; and NFHS-6, 2023-24), covering 34 geographically comparable states and Union Territories. Descriptive statistics, percentage-point changes, coefficients of variation and Spearman’s rank correlations were used to examine changes in the prevalence of non-institutional deliveries, geographical disparities and the consistency of state-level rankings over time.

The national prevalence of non-institutional deliveries declined from approximately 21% in NFHS-4 to below 10% in NFHS-6. However, the magnitude and pace of reduction varied considerably across states, with most recording a slower decline between NFHS-5 and NFHS-6. A few states, including Kerala, Rajasthan and Madhya Pradesh, recorded increases in the latest round. Nagaland consistently recorded the highest prevalence of non-institutional deliveries across all three rounds (67.0%, 54.3% and 37.8%), while Arunachal Pradesh achieved the largest overall reduction of 36 percentage points. The equal-state mean prevalence declined from 18.5% to 8.1%. Although absolute geographical variation narrowed, relative variation increased, with the coefficient of variation rising from 83.6% to 110.2%. Relative state rankings remained remarkably consistent across survey rounds (Spearman’s ρ=0.956 between NFHS-4 and NFHS-6), indicating the persistence of relative geographical disparities despite substantial improvements in overall coverage.

The slowing pace of reduction and the persistence of geographical disparities suggest that the last mile of institutional delivery coverage presents a potentially different and more complex public health challenge than that addressed by earlier coverage expansion efforts. Non-institutional deliveries should be considered a potential marker of residual inequity, requiring geographically differentiated, integrated and context-responsive interventions rather than a uniform programme response. Policy priorities include reassessing the adequacy of existing maternal health schemes, allocating resources proportionate to disadvantage, strengthening functional service provision and financial protection, and ensuring respectful and culturally acceptable maternity care. Progress towards universal institutional delivery coverage must be assessed not only through aggregate improvements in service utilisation but also through reductions in persistent inequities in access to safe, quality maternity care, while respecting women’s agency and informed choices to not access the institutional for a delivery.

## INTRODUCTION

One of the key global strategies for improving maternal and newborn health outcomes has been to promote deliveries assisted by skilled birth attendants with access to quality institutional maternity care and emergency obstetric services [1]. To ensure safe and healthy outcomes for mothers and newborns, the presence of skilled birth attendants and linkages to emergency services are more important than the place of delivery [2]. However, given that in low- and middle-income countries (LMICs), skilled birth attendants and emergency obstetric care are usually available only at healthcare institutions, health systems in these settings continue to prioritise expanding the coverage of institutional deliveries [3].

The *Lancet Global Health Commission on High Quality Health Systems* notes how the “access outcome” has dominated national maternal health agendas in several LMICs, even when the quality of care remains suboptimal [4]. This narrow focus on reducing the numbers of non-institutional deliveries without a corresponding focus on improving quality of maternal care, may contribute to preventable maternal morbidity [3,4]. The Lancet Commission points out that high quality health systems require “new models of governance, provider training, service delivery, and community involvement” – which have not received the same emphasis as ensuring that deliveries take place in institutions [4]. The ongoing focus on institutional deliveries has introduced the challenges of over-medicalisation of childbirth, even while the place of delivery alone does not guarantee improved maternal health outcomes: a Lancet review [1] lists continuous electronic foetal monitoring, episiotomies, or enemas on admission for labour as examples of potentially unnecessary interventions. Despite these limitations, governments, particularly in LMICs, continue to use institutional delivery coverage as a proxy indicator of improved maternal health outcomes. However, the ongoing efforts to expand coverage, have not always been accompanied by corresponding improvements in health system capacity and quality of care.

India, the most populous LMIC, is no exception to this. With a maternal mortality ratio of 87 per 100,000 live births [5], India has sought to improve maternal health outcomes through a dual strategy of incentivising institutional deliveries and reducing the financial barriers to accessing institutional maternity care. Schemes launched in 2005 and 2011 – the *Janani Suraksha Yojana* (JSY) and the *Janani Shishu Suraksha Karyakram* (JSSK) – provided conditional cash incentives and cashless maternity services for delivery and related diagnostics for women delivering at a healthcare institution. More recent initiatives, such as the 2017 Labour Room Quality Improvement Initiative [6] and the 2019 SUMAN Framework for respectful maternity care [7] have also put the spotlight on improving quality of maternity care and ensuring respectful and dignified childbirth.

However, the evidence for the operationalisation of the guidelines into improved delivery experiences for women, is mixed: evidence indicates that a lack of respectful behaviour and discriminatory provider attitudes deter women from accessing institutional maternity care [8,9]. The evidence indicates that opting for a non-institutional delivery is not just a result of failed access for women; it may also reflect an active choice and a rejection of the discrimination and disrespect that women, especially those from socially and economically marginalised groups, face at the institution [10–12]. Notwithstanding these limitations, in settings such as India, where access to skilled birth attendance and emergency obstetric care outside healthcare institutions remains limited, the prevalence of non-institutional deliveries continues to be an important proxy indicator of potential gaps in access to maternal healthcare.

Against this background, the present study examines changes in the prevalence of non-institutional deliveries across all states and union territories in India over approximately a decade. A disaggregated analysis of Indian states is likely to reveal wide variations in the prevalence of NIDs. Given the substantial differences across states in maternal health outcomes and sociodemographic characteristics, it is important to examine the burden of NID at the state level and analyse the implications of these variations. By examining the magnitude and direction of changes in the rates of non-institutional deliveries, the study identifies geographical variations in progress and areas where coverage gaps persist or have narrowed substantially. The findings will contribute to a better understanding of India’s uneven progress towards maximising women’s access to institutional maternity care and highlight geographical areas that may require greater policy and programmatic prioritisation.

## MATERIALS AND METHODS

### Design and Setting

The study uses data from the population level National Family Health Survey (NFHS) conducted by the Ministry of Health and Family Welfare, Government of India, with the International Institute of Population Sciences (IIPS), Mumbai, as the nodal agency for conducting the survey. The NFHS is a nationally representative multi-stage survey comprising a representative household sample from all states and union territories across India. This survey provides information on fertility, infant and child mortality, family planning, maternal and child health, and nutrition.

Six rounds of the NFHS have been conducted till date, starting with the first round in 1992-93 and the most recent sixth round in 2023-24. The surveys are conducted approximately every five years. This analysis used state- and union territory-level estimates of prevalence of non-institutional deliveries over the past decade, viz. from NFHS-4 (2015-2016), NFHS-5 (2019-21) and NFHS-6 (2023-24). India currently has 28 states and eight Union Territories; however, political boundaries change over time, as new states are formed from existing ones, resulting in different number of total states in each round. Table 1 below presents the number of states and UTs covered by each of the last three NFHS rounds.

**Table 1:** Number of states and union territories (UTs) over the NFHS rounds.

| **Round** | **Year** | **# of states covered** | **# of Union Territories covered** | **Total** |
|---|---|---|---|---|
| NFHS-4 | 2015-16 | 29 | 7 | 36 |
| NFHS-5 | 2019-21 | 28 | 8 | 36 |
| NFHS-6 | 2023-24 | 27 | 8 | 35 |

### Sampling and Sample Size

NFHS uses a stratified, multistage sampling design to obtain representative estimates at the national and state/union territory levels, and for most key indicators at the district level. Primary sampling units were selected at the first stage, followed by households at the second stage. In rural areas, villages were selected as primary sampling units, followed by random selection of households within each selected village. In urban areas, Census Enumeration Blocks / Urban Frame Survey Blocks were selected first, followed by household selection.

### Variables

This study used the state- and union territory-level estimate of non-institutional delivery prevalence in India. The survey asked women, “Where did you give birth to (name of child)?” and provided three broad options: home, public health sector and private health sector. Sub-options were provided as follows:

- Home: Your home; Parents’ home; other home
- Public health sector: government or municipal hospital; district hospital; Urban Health Centre (UHC); Community Health Centre (CHC) or rural hospital or Block Primary Health Centre; Primary Health Centre (PHC) or Additional PHC; Health and Wellness centre; Sub centre; government or Ayush hospital; other public sector health facility; NGO, Trust Hospital or clinic.
- Private health sector: private hospital or maternity home clinic; private Ayush hospital; other private sector health facility.

Numbers recorded against the response “Home” were classified as non-institutional delivery.

### Data analysis

For NFHS-4 and NFHS-5, individual level data were used to calculate the state- and union territory-level prevalence of non-institutional delivery (NID), defined as deliveries occurring outside healthcare facilities among births in the five years preceding each survey. State/UT prevalence was calculated as the weighted percentage of eligible births classified as non-institutional. For NFHS-6, state/UT level prevalence estimates were extracted from the official fact sheets because individual level data were unavailable at the time of analysis. The analysis dataset therefore comprised state/UT-level estimates from the three survey rounds.

The state/UT was the unit of analysis; individual level associations were not examined. Changes in prevalence between rounds were expressed as percentage-point differences. Across-state summary statistics included the equal-state mean, median, standard deviation (SD), interquartile range (IQR), and coefficient of variation (CV), calculated as SD divided by the mean and multiplied by 100. Spearman’s rank correlation coefficient (ρ) was calculated for each pair of survey rounds to assess the consistency of state/UT rankings in NID prevalence over time. Data were analysed using IBM SPSS Statistics (Version 31) and Microsoft Excel.

### Ethical considerations and data quality

This study is based exclusively on secondary analysis of data from the NFHS survey databases. Survey protocols of each round were reviewed and approved by the Institutional Review Boards of IIPS and ICF International. Informed consent was obtained from all participants in each round, and measures were implemented to ensure privacy, confidentiality and safeguarding of respondents, in adherence with the global standards set by the Demographic and Health Survey (DHS) modules. The present analysis uses data that are publicly available on the NFHS portal and no additional institutional ethical clearance was required.

## RESULTS

The proportion of non-institutional deliveries in India has consistently dropped over the past decade from almost 21% in NFHS-4 to less than 10% in NFHS-6. However, this did not translate to corresponding reduction in rates for all states in each round – refer to Figure 1 for state-wise percent-point change for non-institutional delivery prevalence across NFHS-4, NFHS-5 and NFHS-6.

**Figure 1:**
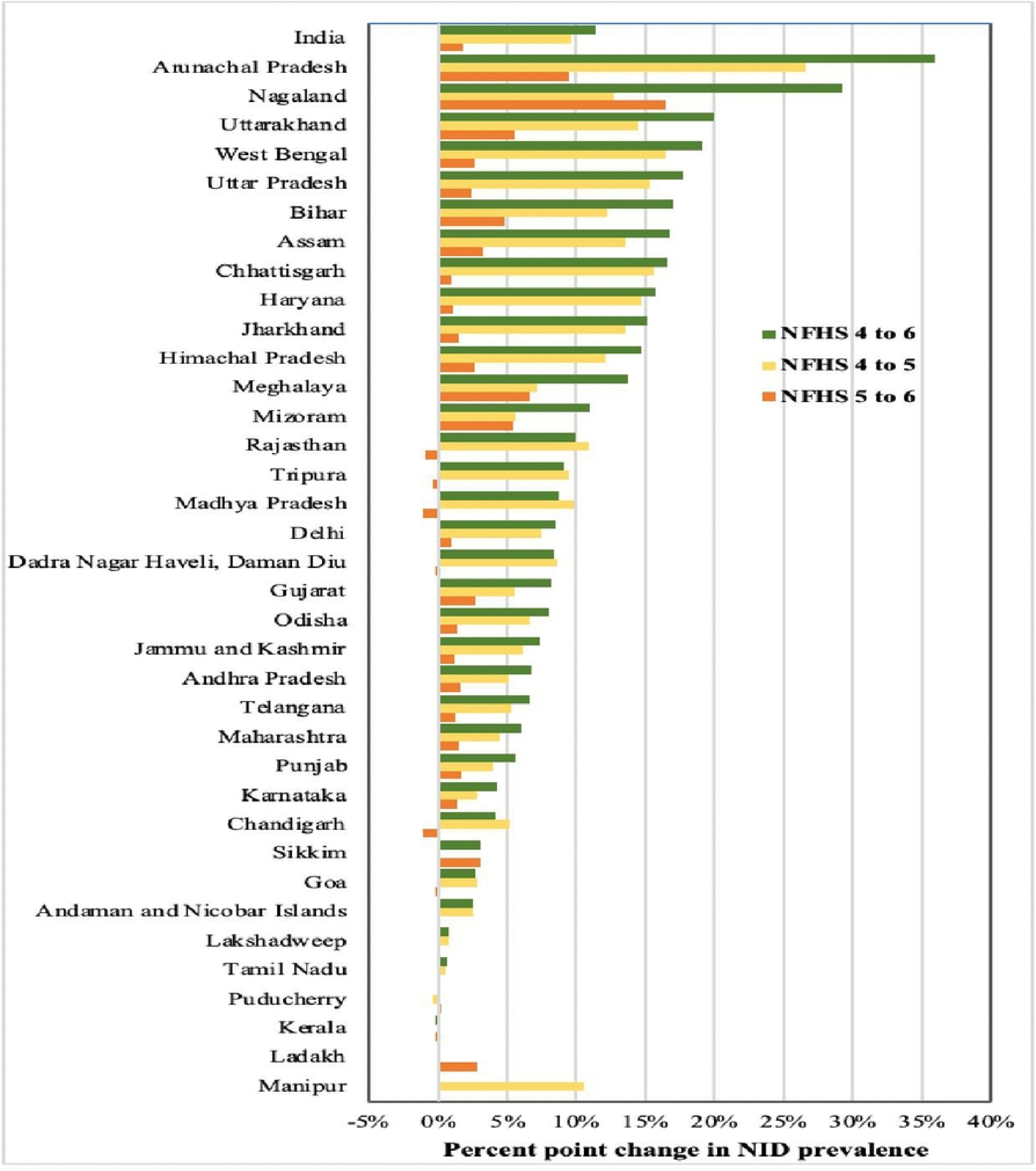
state-wise percent-point change for non-institutional delivery prevalence across NFHS-4, NFHS-5 and NFHS-6

In NFHS-4, India recorded an NID prevalence of close to 21 percent, which dropped to under 10 percent in NFHS-6. However, the rates in states vary widely, with Nagaland recording almost 38 percent and Meghalaya recording almost 35 percent in NFHS-6, and states such as Tamil Nadu, Kerala, Puducherry – among others – recording less than one percent NID.

Between NFHS-4 and the present, NIDs have consistently reduced for the country as a whole; most states are part of this trend of reduction over three rounds. However, the magnitude of decline varied between the rounds. Haryana recorded a decrease in NID by almost 15 percentage points between NFHS-4 and 5, but only by one percentage point (pp) between NFHS-5 and 6. Similarly, Jharkhand saw a reduction of more than 13 pp followed by less than two pp across the rounds. Nagaland is the only state that recorded a higher percentage point (16.5 pp) in the current round, compared with the previous one (12.8 pp).

Between NFHS-4 and 6, Arunachal Pradesh recorded the maximum reduction by 36 pp, followed by Nagaland which recorded a reduction by 29 pp. In several states the prevalence of NID declined more sharply between NFHS-4 and 5, than between NFHS-5 and 6. These include states such as Chhattisgarh (30% to 14% to 13%), Delhi (16% to 8% to 7%), and West Bengal (24% to 7.7% to 5%).

A few states showed an increase: NID in Rajasthan reduced from 16% in NFHS-4 to 5% in NFHS-5 but then went up to 6% in NFHS-6; Madhya Pradesh dropped from 19% to 9% but went up to more than 10%. Kerala, despite its overall very low rates of NID, recorded small increases in both rounds.

The northeastern states have some of the highest NID rates for all three NFHS rounds: Nagaland, despite its reductions in each successive round, is the one with the highest prevalence for all three rounds (67.0% to 54% to 38%) – remaining the state with the highest NID rate each round. This is followed by Meghalaya (48.2% to 41% to 34.4%) and Arunachal Pradesh (47.3% to 20.7% to 11%). Figure 2 presents a heatmap showing the prevalence across states for each round. [Supplementary Table 1 presents the state-wise prevalence of non-institutional deliveries for the three rounds, with inter-round rate of change.]

**Figure 2:**
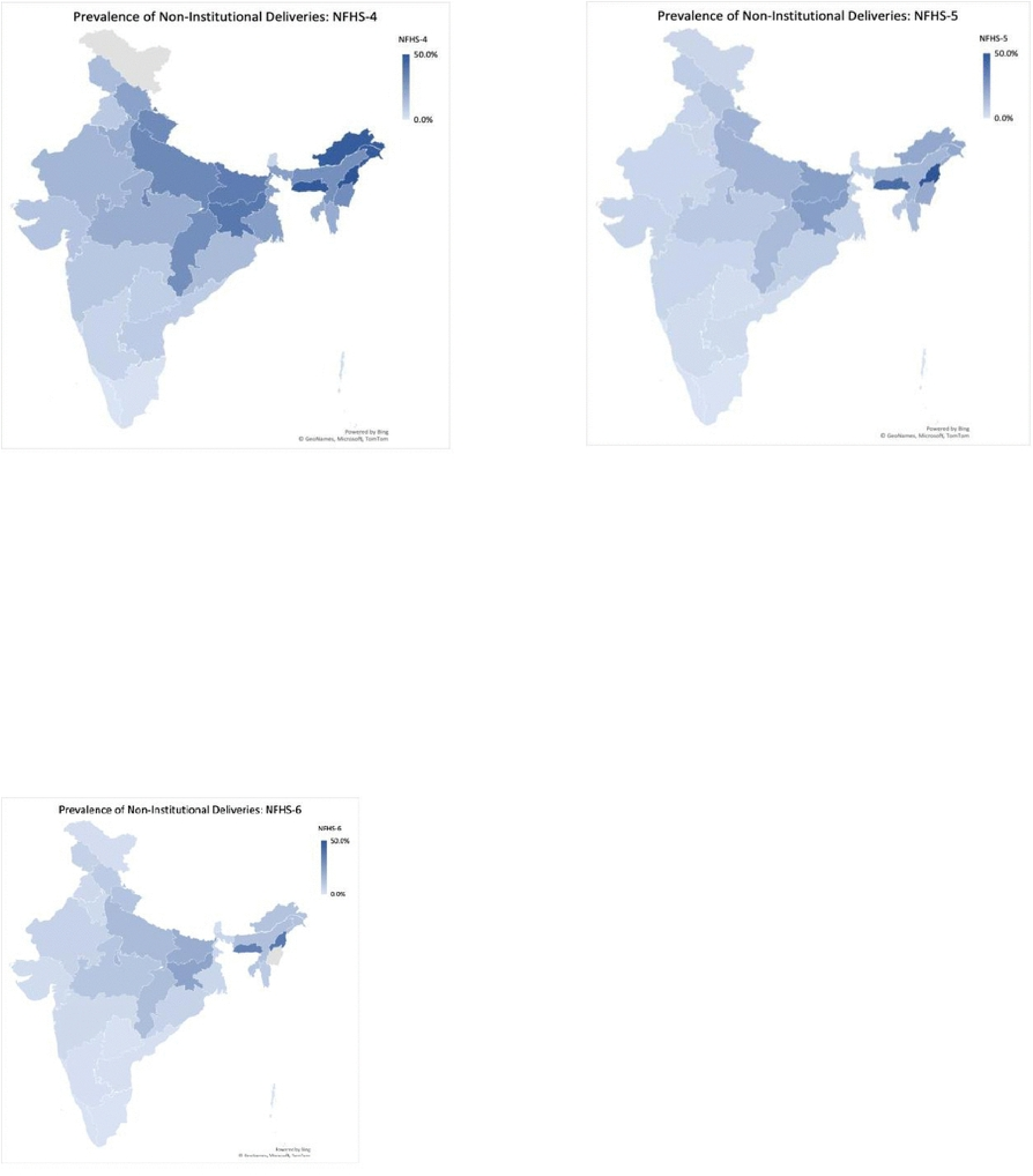
Heatmap for state and UT level distribution of the prevalence of NID in each of the three NFHS rounds

Across the state- and union territory-level estimates, the equal-state mean prevalence of non-institutional deliveries declined from 18.5% (95% CI: 13–24) in NFHS-4 to 10.3% (95% CI: 6.2–14.4) in NFHS-5 and 8.1% (95% CI: 4.9–11.2) in NFHS-6. This represents an overall decrease of 10.4 percentage points between NFHS-4 and NFHS-6. Absolute variation across states/UTs narrowed over the period; the standard deviation fell from 15.5 to 8.9 pp, while the IQR declined from 20.0 to 9.3 pp. In contrast, the coefficient of variation, which measures dispersion relative to the mean, increased over the period. Thus, although absolute geographical variation declined, relative variation increased. (Refer to Table 2 for summary statistics of state and UT level prevalence across the three NFHS rounds).

**Table 2:**
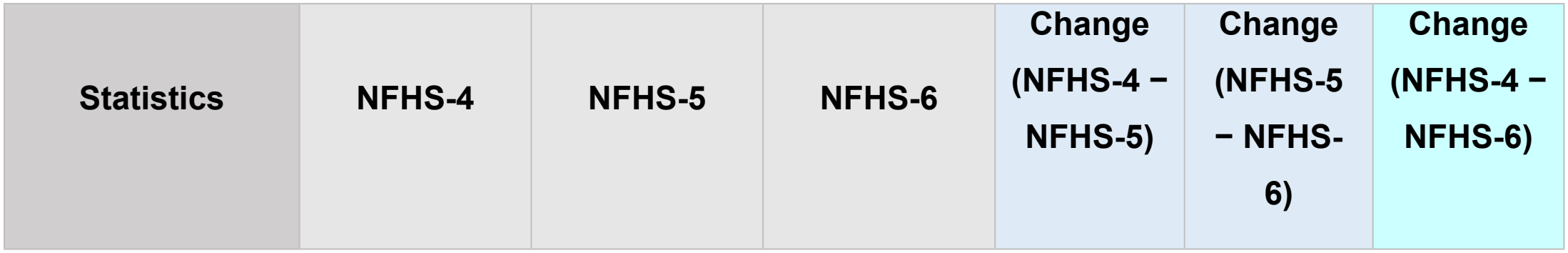
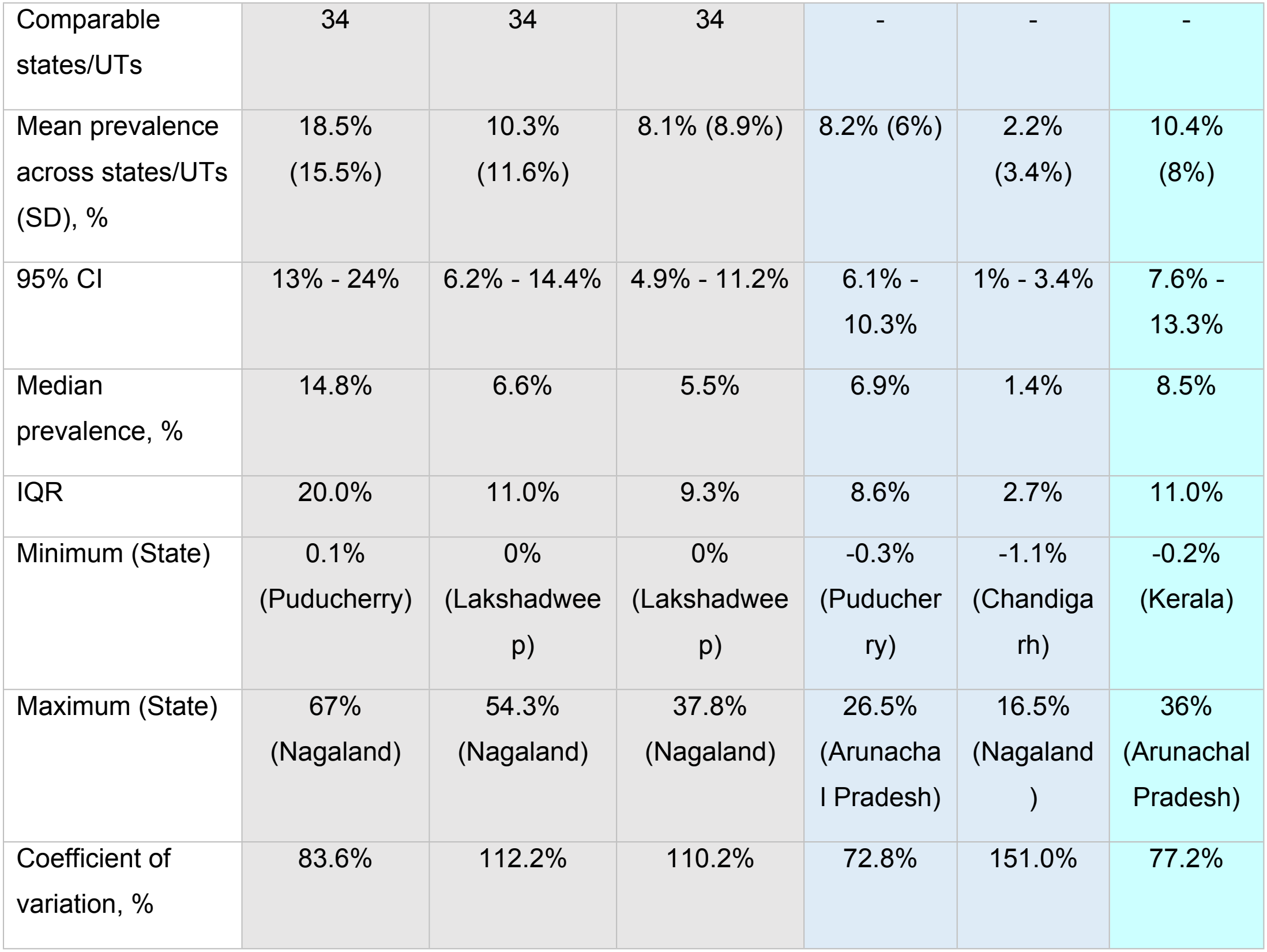
Summary statistics of state and UT-level non-institutional delivery prevalence across the NFHS rounds.

State/UT rankings were strongly correlated across all pairs of survey rounds. Spearman’s ρ was 0.948 between NFHS-4 and NFHS-5, 0.964 between NFHS-5 and NFHS-6, and 0.956 between NFHS-4 and NFHS-6 (Table 3). The high Spearman’s rank correlation coefficients indicate that, despite the decline in mean NID prevalence, the relative rankings of states remained largely unchanged.

**Table 3:** Spearman’s rank correlations for NID prevalence across states and UTs across NFHS Rounds.

| **Round comparison** | **Spearman’s ρ** |
|---|---|
| NFHS 4-5 | 0.948 |
| NFHS 5-6 | 0.964 |
| NFHS 4-6 | 0.956 |

## DISCUSSION

This ecological study analysed the trends of non-institutional deliveries prevalence across states and union territories in India, using data from NFHS-4, 5 and 6, spanning close to a decade; it also mapped NID variations across states and UTs. While India has more than halved its NID rates in the last decade, the magnitude of decline has varied across states. For the majority of states, the decline was much sharper between NFHS-4 and 5 than between NFHS-5 and 6. In a few cases, the prevalence increased either between NFHS-4 and 5 or between NFHS-5 and 6. Also, the geographical disparities remained largely unchanged: states with some of the highest NID in NFHS-4 continued to have the relative highest prevalence in NFHS-6, despite reductions over time.

The relative slowing of reduction rate between NFHS-5 and 6, likely reflects a combination of factors. These include the challenges of reaching populations in geographically inaccessible areas and the barriers that women continue to face in accessing institutional care, despite the implementation of several programmes and schemes aimed at promoting institutional deliveries. Examining trends over an earlier period, viz. NFHS-3 and 4, Chandra et al. [13] point out the steeper decline of NIDs between NFHS-3 (61 percent) and NFHS-4 (21 percent) compared to the relatively smaller decline between NFHS-4 and 5 (11 percent). They suggest that the slowing rate of reduction is because the concentration of existing NIDs is disproportionately among women whose disadvantages are several and intersecting. This trend of relative slowing down continues to NFHS-6, implying a further slowing down in the next round, as the national rate approaches a hundred percent. In other words, institutional delivery coverage is approaching saturation, reflecting the law of diminishing returns. A state with a relatively high NID prevalence has greater scope for an absolute reduction compared to one where the baseline rate is already very low. Consequently, percentage-point reductions naturally tend to become smaller as prevalence approaches zero.

The initial rapid phase of expansion, particularly from the mid-2000s is likely to have reached women whose barriers to institutional delivery could be addressed through key government interventions, including cash incentives, transport support, community health worker-led awareness and mobilisation, and improvements in the quality of facility-based care. However, barriers to institutional delivery do not operate uniformly for all women. Those who continue to remain outside the ambit of the institution are those who likely face multiple, often overlapping, barriers that fail to be addressed by a series of standalone schemes. Studies have shown that notwithstanding financial support provided under JSY or free entitlements under the JSSK, households continue to incur expenditure associated with institutional delivery. A study [14] using NFHS-5 data found that women who delivered in public facilities and availed the benefits also spent an average of INR 2,067 (around USD 29 in 2020-21, the year NFHS-5 was published). This is an exceptionally high amount for women from economically marginalised sections, and the authors concluded that the existing schemes fail to protect poorer households from catastrophic expenditure in several states, discouraging women from opting for institutional deliveries. Another study [15] discusses how the existing practice of touts or even facility staff taking bribes from women to release their cash incentives for institutional deliveries, increase the likelihood of women deciding to have their deliveries outside the institution. Other women maybe consciously rejecting the institution for reasons discussed earlier – including prior experiences of discrimination or abuse, and low trust on formal healthcare providers [11,16].

Chandra et al. [13] studied NFHS-5 data and found NID rates to be disproportionately concentrated among extremely poor households, where household wealth, education levels, and media exposure were very low – also reported in a study of nine states with poor maternal health indicators [17]. Sardar et al. [18] and Ou et al. [19] demonstrated that financial constraints, transport difficulties, social and household restrictions and women’s limited decision-making autonomy are associated with a higher likelihood of NIDs. Improving physical access or reducing direct expenditure may be insufficient when women also face restrictions on mobility, limited household support or exclusion from information and services. Analysis of the individual level data would help answer this question more critically.

A few states showed increase in NID: the marginal increase for Kerala is treated with caution given its otherwise very high indices in maternal health [20]. Kerala’s rate of institutional delivery is very high at more than 99 percent, despite the marginal though consistent decrease over the three rounds. Information obtained through an application filed under India’s Right to Information (RTI) Act revealed that between 2022 and 2026, Kerala recorded 1,782 non-institutional deliveries, resulting in 52 stillbirths and 29 newborn deaths within the first few days of life [21]. Activists in favour of institutional deliveries demand making hospital deliveries mandatory and insist that the government needs to be more strategic in its focus on the districts that bear a larger proportion of NIDs [22]. Jose et al. [23] discuss the relatively lower uptake of institutional deliveries among tribal women, compared to non-tribal women in Kerala. However, it needs to be recognised that high performing states are very likely to also have these residual pockets – that are probably a mix of existing inequity at times and of women’s choice to not access existing services.

Madhya Pradesh, which performs relatively poorly on maternal health indicators, also recorded an increase in NID prevalence. Madhya Pradesh faces several challenges related to maternal and newborn health – it has the highest neonatal, infant and under-five deaths and the third highest maternal mortality ratio in the country [24]. Socioeconomic factors, including low awareness of services, increased trust on traditional midwives and lack of trust on skilled providers account for the overall high rate of NID for Madhya Pradesh [25]. Rajasthan is another state that showed increase in NID in the present NFHS round despite substantial progress in prior rounds. A key reason could be the delayed payments to women for delivering at the institution. The 16^th^ Common Review Mission (2024) notes that payments to women under the JSY were delayed in Rajasthan, “which was negatively affecting the institutional deliveries” (p. 40) [26]. Another qualitative study from Rajasthan [27] identified seasonal migration, geographical isolation of women, caste-based discrimination and lack of timely transportation as some of the key reasons why women opted for NIDs. A UNFPA Rajasthan report indicates that NIDs are disproportionately concentrated among rural, low-income Muslim women [28]. The recent increase in caste and religion-based polarisation in states such as Rajasthan may also have contributed to the further alienation of lower-caste women and economically disadvantaged Muslim women from formal healthcare institutions.

The disruptions caused by the COVID pandemic in 2020-21 may explain some of the increases in NIDs. Sharma et al. [29] analysed microdata on maternal and child health from the Health Management Information System to understand the impact of COVID-19 on maternity services in India and found a steep decline in antenatal registration for most states – except for Sikkim, Telangana, Maharashtra and Andhra Pradesh – in the post-COVID year compared with the pre-COVID year. They also note a marginal increase in NIDs in the post-COVID year for most states, including Kerala, and the northeastern states of Tripura and Sikkim.

The northeastern states – Nagaland, Meghalaya, Arunachal Pradesh and Assam in particular – have some of the highest NID rates in the country. A mixed-methods study from Nagaland [30] found that 40 percent of the women delivered at home while less than four percent had all four antenatal check-ups. Factors driving NID in Nagaland include the lack of a functional health facility in the area, the level of education and the mother’s self-esteem; the tribal population perceived the health facility as largely unsympathetic to their traditional beliefs and practices and considered it as a last resort. Research from Meghalaya [31] found institutional deliveries hovering around 50 percent and identified difficult terrain, lack of transport and trained personnel, inadequate infrastructure and limited trust in health services as factors associated with low uptake of institutional deliveries. A qualitative study from Meghalaya [32] continues to be relevant: the study found high confidence in the skills of traditional birth attendants, coupled with women’s poor perception of health facilities and lack of awareness of relevant government schemes. Coupled with these, the difficult terrain increased the likelihood for women to opt for home-based delivery. Data from the North Eastern Council report [33] (p. 560) shows that of the total 146 PHCs in Arunachal Pradesh, only 44% are functional on a 24/7 basis, and only 61% have staff nurse posted. For Assam, this data drops to 33% and 15% respectively – these gaps can negatively impact the uptake of institutional deliveries. While Sikkim has the lowest NID in the northeastern region, the NEC Yearbook data supports this with 100% of its 24 PHCs functional 24/7, and staff nurses posted in all. A study of the spatial pattern and factors associated with maternal healthcare utilisation in this region [34] also found poorer uptake of national level schemes in most of the northeastern states.

However, despite being part of the northeastern region, Arunachal Pradesh demonstrates the highest percentage point reduction over the study period. It is worth noting that Arunachal Pradesh was found to be the state with the maximum capacity to utilise both PHC and CHC level services, both of which include maternity care [35]. The authors found that the state consistently strengthened its public healthcare capacity especially for tribal areas. Arunachal Pradesh also has a strong public private partnership model with local NGOs that team up with the government to provide primary healthcare, including maternal services, at several of the PHCs and CHCs. An annual report from one of the leading NGOs shows a sharp increase of institutional deliveries at the PHCs [36]. Finally, the government’s push to introduce a sufficient number of ambulances to cover transportation in the hilly areas in 2021, is likely to have played a role in supporting more women to reach the institution [37].

Finally, the persistence of relative state-level rankings suggests that addressing entrenched barriers to healthcare utilisation may take longer than expanding service provision or increasing overall coverage. Dandona et al. [38] explore geographical inequality impacting maternal health access using NFHS-4 and NFHS-5 data and find substantial gains in uptake of maternal healthcare coexist with geographical inequalities. They found geographical inequalities particularly high in some of the northeastern states including Nagaland, Meghalaya, and Manipur. In a systematic review of barriers to obstetric care in India [39], the authors identified distance, poor road conditions, high healthcare costs, inadequate infrastructure and shortages of essential supplies among the principal barriers affecting service utilisation. This draws attention to the reality of financial barriers continuing to shape utilisation despite the multiple government schemes that seek to address this.

## Policy Implications/Recommendations

The findings suggest that India has made commendable progress in expanding institutional deliveries; the last mile should not be approached merely as an extension of earlier efforts to expand coverage, but needs to consider factors – besides financial ones – that are likely contributing to the barriers to institutional deliveries.

Given the changing distribution and nature of NID over the past two decades, there is a need to reassess the design and implementation of existing maternal health schemes. Financial incentives that were effective during the initial expansion of institutional delivery coverage may be inadequate for women who experience extreme economic deprivation and intersecting barriers. Revisiting the eligibility criteria, quantum and timing of financial assistance, and expanding financial protection to account for indirect and opportunity costs of institutional deliveries, could be considered.

Also, it is important to recognise that achieving a hundred percent coverage need not be the driving aim; rather, making the system ready to ensure access and provide respectful maternity care for those who choose to access it, is an equally critical policy priority. The persistence of state-level rankings despite substantial improvements in coverage also underscores the need for geographically differentiated strategies. States with consistently high NID prevalence, those experiencing stagnation or reversals, and those approaching universal institutional delivery coverage are likely to require different policy responses. Accordingly, differentiated allocation for the states could lead to focused strategies that are culturally and contextually specific for the states in questions.

As a result, routine monitoring of maternal health services should place greater emphasis on sub-state variations and equity in service utilisation, alongside overall coverage. Understanding the circumstances of non-institutional deliveries, including barriers to timely access, perceived quality of care, community preferences and women’s agency, would further help distinguish different pathways leading to childbirth outside facilities.

## Limitations

This study has some limitations.

First, it used state- and union territory-level estimates; therefore, the findings describe geographical patterns and cannot be used to infer individual-level risks or associations.

Second, NFHS-4 and NFHS-5 state-level estimates were calculated from individual-level survey data, whereas NFHS-6 estimates were extracted from published fact sheets because its individual-level data for NFHS-6 were unavailable at the time of this analysis. Consequently, estimates and their sampling uncertainty could not be recalculated in exactly the same way across all rounds. This is particularly relevant for smaller states and union territories, where estimates may be less precise. Some of these limitations can be addressed once the full report is published and individual level data are available for NFHS-6. The possibility of sampling errors cannot be ruled out either – however, without the full dataset, it is not possible to ascertain if the small increases actually seem larger than would be expected from sampling variations.

Third, the analysis covers only three NFHS rounds, so it cannot describe year-to-year changes between surveys or establish the effects of specific policies or programmes.

Finally, administrative boundary changes and the absence of an NFHS-6 estimate for the state of Manipur – possibly owing to ongoing conflict in the region [40] – limited direct comparison of some state/UT estimates across rounds. Also, Ladakh was not reported separately in NFHS-4, as that was before political boundaries were reorganised and Ladakh was recognised as an independent Union Territory. The analysis should therefore be interpreted as a comparison of the available, geographically comparable estimates.

## CONCLUSIONS

India has made remarkable progress in reducing non-institutional deliveries over the past decade. However, the slowing pace of reduction and the persistence of geographical disparities suggest that the last mile of coverage of non-institutional deliveries presents a different and potentially more complex challenge than that addressed by earlier efforts to expand institutional delivery coverage. The remaining NIDs are likely to be increasingly concentrated among populations facing multiple, intersecting disadvantages that cannot be adequately addressed through standalone interventions.

The consistently high burden in certain states, despite improvements over time, also indicates that gains in overall coverage have not necessarily translated into corresponding reductions in geographical inequalities. Reaching the last mile will therefore require moving beyond broad-based approaches towards identifying and addressing the specific circumstances that continue to prevent women from accessing institutional maternity care. However, it is important to recognise that the primary objective of maternal health programmes is to ensure safe childbirth through skilled birth attendance and timely access to emergency obstetric care, rather than requiring all women to deliver at the institution. Until India is able to ensure reliable access to skilled birth attendance outside healthcare institutions, supported by functional referral systems and emergency obstetric services, promoting institutional deliveries will remain an important public health strategy. The emphasis, thus needs to be on making institutional maternity care accessible, functional, safe, respectful and culturally acceptable, rather than pursuing universal institutional delivery as an end in itself. This must also allow space for women to make informed choices regarding their place of delivery, including the choice not to deliver at an institution, without coercion, discrimination or denial of continued maternity care.

## Data Availability

No data was generated by this study. Data from the NFHS was used, which is a dataset publicly available for researchers.

## ACKNOWLEDGEMENTS

We express our gratitude to our colleagues Priyansh Nathani and Eeshan Chowdhary for their support.

## REFERENCES

1. Miller S, Abalos E, Chamillard M, Ciapponi A, Colaci D, Comandé D, et al. Beyond too little, too late and too much, too soon: a pathway towards evidence-based, respectful maternity care worldwide. The Lancet. Lancet Publishing Group; 2016. pp. 2176–2192. doi:10.1016/S0140-6736(16)31472-6

2. Hernández-Vásquez A, Chacón-Torrico H, Bendezu-Quispe G. Prevalence of home birth among 880,345 women in 67 low- and middle-income countries: A meta-analysis of Demographic and Health Surveys. SSM Popul Health. 2021;16. doi:10.1016/j.ssmph.2021.100955

3. Montagu D, Yamey G, Visconti A, Harding A, Yoong J. Where do poor women in developing countries give birth? a multi-country analysis of Demographic and health survey data. PLoS One. 2011;6. doi:10.1371/journal.pone.0017155

4. Kruk ME, Pate M. The Lancet Global Health Commission on High Quality Health Systems 1 year on: progress on a global imperative. The Lancet Global Health. Elsevier Ltd; 2020. pp. e30–e32. doi:10.1016/S2214-109X(19)30485-1

5. OFFICE OF THE REGISTRAR GENERAL I. Special Bulletin on Maternal Mortality in India (2022-24) Sample Registration System. 2026 May. Available: https://censusindia.gov.in/census.website/data/SRSMMB

6. Ministry of Health and Family Welfare I. LAQSHYA: Labour Room Quality Improvement Initiative. 2017. Available: https://nhm.gov.in/images/pdf/programmes/maternal-health/guidelines/Lakshya.pdf

7. Ministry of Health and Family Welfare I. SUMAN Framework. 2019 [cited 8 Dec 2026]. Available: https://nhsrcindia.org/sites/default/files/2021-06/1.SUMAN%20Framework_14.11.2019.pdf

8. Mayra K, Matthews Z, Padmadas SS. Why do some health care providers disrespect and abuse women during childbirth in India? Women and Birth. 2022;35: e49–e59. doi:10.1016/j.wombi.2021.02.003

9. Ansari H, Yeravdekar R. Respectful maternity care during childbirth in India: A systematic review and meta-analysis. J Postgrad Med. 2020;66: 133–140. doi:10.4103/jpgm.JPGM_648_19

10. Roy P, Sivakami M, Shrivastava S. Women’s narratives of disrespect and abuse during facility-based childbirth in Kolkata, India. J Biosoc Sci. 2025. doi:10.1017/S0021932025000173

11. Sharma SK, Rathod PG, Tembhurne KB, Ukey UU, Narlawar UW. Status of Respectful Maternity Care Among Women Availing Delivery Services at a Tertiary Care Center in Central India: A Cross-Sectional Study. Cureus. 2022. doi:10.7759/cureus.27115

12. Ghoshal R, Madhiwalla N, Jesani A, Samant P, Badhwar V, Surve S. The absent discourse of communication: Understanding ethics of provider-patient relationship in six hospitals in urban India. J Med Ethics Hist Med. 2013;6.

13. Chandra R, Patel JK, Srivastava S, Mukherjee S, Singh A. Examining the unfair concentration of non-institutional deliveries among poor households in India: a study of predictors and wealth-based inequality. BMC Womens Health. 2025;25. doi:10.1186/s12905-025-03819-8

14. Manna S, Singh D, Ghosal S, Rehman T, Kanungo S, Pati S. Out-of-pocket expenditure and its correlates for institutional deliveries in private and public healthcare sectors in India: findings from NFHS 5. BMC Public Health. 2023;23. doi:10.1186/s12889-023-16352-w

15. Landrian A, Phillips BS, Singhal S, Mishra S, Kajal F, Sudhinaraset M. Do you need to pay for quality care? Associations between bribes and out-of-pocket expenditures on quality of care during childbirth in India. Health Policy Plan. 2020;35: 600–608. doi:10.1093/heapol/czaa008

16. Gowda BC, Rustagi N, Mittal A, Thirunavukkarasu P, Srinivasan S, Sachin J, et al. Respectful maternity care and its determinants in public health facilities of thar desert district, India: a mixed methods approach. Reprod Health. 2026. doi:10.1186/s12978-026-02427-5

17. Saha R, Paul P. Institutional deliveries in India’s nine low performing states: levels, determinants and accessibility. Glob Health Action. 2021;14. doi:10.1080/16549716.2021.2001145

18. Sardar SS, Mandal M, Bhattacharya S. Analysing Determinants of Institutional Delivery in NFHS-5: A Comprehensive Study in India with a Focus on Caste Dynamics. Millennial Asia. 2026;17: 423–450. doi:10.1177/09763996241236243

19. Ou CY, Yasmin M, Ussatayeva G, Lee MS, Dalal K. Maternal Delivery at Home: Issues in India. Adv Ther. 2021;38: 386–398. doi:10.1007/s12325-020-01551-3

20. Kallempadam A, Kumar SP. State-Level and Regional Variation in Maternal Healthcare Utilization in India: An Ecological Analysis of NFHS-6 (2023–24). Healthline. 2026;17: 289–295. doi:10.51957/Healthline_857_2026

21. Web-Desk. Home births continue to claim newborn lives in Kerala, RTI data reveals. Kaumudi Online. 29 Jul 2026.

22. Kumar D V. Unsafe, untrained, unseen: how planned homebirths threaten Kerala’s healthcare legacy. South First. 16 May 2025.

23. Jose J, Sarkar S, Kumar S, Kar S. Utilization of maternal health-care services by tribal women in Kerala. J Nat Sci Biol Med. 2014;5: 144–147. doi:10.4103/0976-9668.127314

24. ihat. Maternal and Neonatal Health in Madhya Pradesh: Trends, Insights and Scope. In: ihat.

25. Bhatt P, Awasthi A. Community-led solutions to promote safe institutional deliveries in scattered tribal settlements of Madhya Pradesh, India. Int J Equity Health. 2026;25. doi:10.1186/s12939-026-02849-4

26. Ministry of Health and Family Welfare I. 16th Common Review Mission Report. 2024. Available: https://nhm.gov.in/New-Update-2024-26/CRM/16th_CRM_Report_2024.pdf

27. Khetan M, Dhankhar R, Verma S, Arora S, Sangwan RK, Huda RK, et al. Barriers and facilitators for high-risk pregnancy care: a qualitative study on the perspective of pregnant women of rural Rajasthan. Reproductive Health. 2026;23. doi:10.1186/s12978-025-02233-5

28. UNFPA. Status of Marginalized Populations in Rajasthan - an overview. 2024. Available: https://india.unfpa.org/sites/default/files/pub-pdf/2024-11/Final%20LNOB%20REPORT%20Rajasthan.pdf

29. Sharma S, Singh L, Yadav J, Gupta U, Singh KJ, Rao MVV. Impact of COVID-19 on utilization of maternal and child health services in India: Health management information system data analysis. Clin Epidemiol Glob Health. 2023;21. doi:10.1016/j.cegh.2023.101285

30. Cáceres ÁL, Ramesh RM, Newmai P, Kikon R, Deckert A. Perceptions, health seeking behavior and utilization of maternal and newborn health services among an indigenous tribal community in Northeast India—a community-based mixed methods study. Front Public Health. 2023;11. doi:10.3389/fpubh.2023.1139334

31. Desai S, Sivaram S, Ramkumar S, Dohtdong P, Nanda A, Ramesh S, et al. “It’s Everyone’s Problem”: Institutionalising Multisectoral Action for Maternal Health in Meghalaya, India. Ann Glob Health. 2025;91. doi:10.5334/AOGH.4587

32. Sarkar A, Kharmujai O, Lynrah W, Suokhrie N. Factors influencing the place of delivery in rural Meghalaya, India: A qualitative study. J Family Med Prim Care. 2018;7: 98. doi:10.4103/jfmpc.jfmpc_45_17

33. North Eastern Council G of I. North Eastern Council Yearbook 2025. 2025 Mar. Available: https://necouncil.gov.in/sites/default/files/2026-06/nec-yearbook-2025-1.pdf

34. Gupta G, Rana TS, Karun S, Roy A. Spatial pattern and correlates of maternal healthcare utilization in the North Eastern Region of India: evidence from the National Family Health Survey, 2019–2021. Discover public health. 2025;22. doi:10.1186/s12982-025-00660-0

35. Kumar PK, Shrinivas D, Bhor S, Zadey S. Public health system capacity of tribal and rural areas in India: a retrospective state-level analysis from 2011 to 2021. BMC Public Health. 2026;26. doi:10.1186/s12889-026-27725-2

36. Karuna Trust. Karuna Trust Annual Report 2023-24. 2024. Available: https://www.karunatrust.org/wp-content/uploads/2024/12/Annual_report_2023-2024.pdf

37. DIPR. 108 emergency ambulance services completes one year in state. Arunachal Observer. 24 Jun 2022.

38. Dandona R, Kumar GA, Akbar M, Bhattacharya D, Nanda P, Dandona L. Deferred and referred deliveries contribute to stillbirths in the Indian state of Bihar: Results from a population-based survey of all births. BMC Med. 2019;17. doi:10.1186/s12916-019-1265-1

39. Singh S, Rajak R. Barriers in utilization and provisioning of obstetric care services (OCS) in India: a mixed-methods systematic review. BMC Pregnancy Childbirth. 2024;24. doi:10.1186/s12884-023-06189-x

40. Staff Reporter. Manipur missing in NFHS report. The Sangai Express. 2 Jun 2026.

